# Examining the Implications of Racial and Ethnic Classification for Estimates of Suicidal Ideation Among Indigenous High School Students in California

**DOI:** 10.64898/2026.12.21.26371158

**Authors:** Valentín Quiroz de la Sierra, Marissa Ledesma, Samantha Cruz, Rohan R. Dayal

## Abstract

**Aims:** Conventional approaches to racial and ethnic classification in epidemiological research may exclude substantial proportions of Indigenous populations. In response to recommendations from Indigenous youth partners, this study examined how single-race eligibility criteria influence population representation and the estimated prevalence and temporal trends of suicidal ideation among Indigenous adolescents.

**Methods:** Repeated cross-sectional data came from students in Grades 9–12 who participated in the California Healthy Kids Survey (CHKS) from 2011–12 through 2023–24. In 2020–21, CHKS replaced a single-response race item with a combined race and ethnicity item permitting multiple responses. Two eligibility definitions were compared: respondents identifying as American Indian or Alaska Native (AIAN) alone or Native Hawaiian or Pacific Islander (NHPI) alone (single-race) and respondents reporting AIAN or NHPI identification in any racial combination (any-combination). Unweighted prevalence of past-year suicidal ideation was compared across eligibility definitions and five mutually exclusive identity groups, and an additive decomposition separated changes in prevalence under single-race eligibility criteria from differences attributable to broader eligibility. Confidence intervals (95% CIs) came from 2,000 school-cluster bootstrap replicates.

**Results:** Across 13 survey years, 206,482 records met the analytic eligibility criteria. From 2020–21 through 2023–24, single-race eligibility criteria would exclude 45,675 (65.9%; 95% CI: 64.5–67.2%) of 69,311 records meeting any-combination eligibility criteria. Suicidal ideation prevalence was higher among excluded respondents (21.99%) than among retained respondents (16.08%), a difference of 5.91 percentage points (95% CI: 5.24–6.59). Compared with their single-race counterparts, multiracial AIAN and NHPI respondents had prevalence 6.79 and 5.04 percentage points higher, respectively, excluding respondents identifying as both AIAN and NHPI. In 2023–24, prevalence under any-combination eligibility criteria was 1.55 percentage points higher than prevalence under single-race eligibility criteria in 2019–20, whereas prevalence under single-race eligibility criteria was 1.75 percentage points lower than in 2019–20. Findings were consistent across sensitivity analyses.

**Conclusions:** Single-race eligibility criteria exclude substantial proportions of Indigenous-identifying adolescents and yield lower estimates of suicidal ideation prevalence than broader eligibility criteria. As surveillance systems implement revised federal standards for racial and ethnic data collection, reporting estimates under both eligibility definitions and documenting changes in measurement and classification procedures may improve the interpretation of epidemiological findings. Indigenous communities, whose youth shaped this study’s definitions, must direct decisions about how their populations are defined and represented to ensure equity in population health monitoring.

**Registration:** Open Science Framework rky9j (parent project; analyses here are exploratory).

---

Suicide is among the leading causes of death for adolescents in the United States, but its burden is unevenly distributed across racial and ethnic groups (Curtin & Garnett, 2023; Stone et al., 2023). National school-based surveys consistently show higher prevalence of suicidal thoughts and behaviors among American Indian or Alaska Native (AIAN) and Native Hawaiian or Pacific Islander (NHPI) adolescents than among their White peers (Subica & Wu, 2018).

Suicide prevention planning depends on surveillance systems that estimate prevalence across populations and monitor change over time. In the United States, school-based surveys such as the Youth Risk Behavior Survey (YRBS) and the California Healthy Kids Survey (CHKS) provide data on suicidal thoughts and behaviors alongside race and ethnicity (Brener et al., 2024).

However, these systems can only characterize Indigenous adolescent health to the extent that their measurement and classification procedures capture Indigenous identities. In this study, Indigenous refers to adolescents who identify as AIAN, NHPI, or both, either alone or in combination with other racial or ethnic identities.

Race classification is particularly consequential for AIAN and NHPI populations because multiracial identification is common in both groups. In the 2010 Census, 56% of NHPI people and 44% of AIAN people reported more than one race, the two highest proportions among the five federal racial categories (Norris et al., 2012). Analyses restricted to single-race identification therefore exclude substantial portions of both populations, while differences in how race and ethnicity are classified can substantially alter population estimates (Joshi & Warren-Mears, 2019). NHPI populations face additional measurement challenges when data systems aggregate them with Asian Americans or fail to collect NHPI identity altogether (Morey et al., 2022; Sasa & Yellow Horse, 2022). Individuals excluded by single-race classification may differ systematically from those retained. For example, in the Minnesota Student Survey, adolescents identifying as both Native American and White reported a higher prevalence of lifetime suicidal ideation than those identifying as Native American alone (34.0% vs. 30.4%) (Wiglesworth et al., 2022). Similarly, analyses of earlier CHKS data found higher suicidal ideation among multiracial adolescents than among single-race adolescents across every NHPI subgroup examined (Lui et al., 2024). These findings suggest that single-race classification may not only underestimate the size of Indigenous adolescent populations but also misrepresent the prevalence of suicidal ideation within them.

Few studies have directly examined how race classification affects estimates of suicidal ideation among Indigenous adolescents. National surveillance systems often contain relatively few AIAN observations, and the records that are available may not adequately represent the population (Chan et al., 2026). Existing analyses of YRBS data demonstrate the extent of exclusion under single-race classification, where fewer than one in five AIAN-identifying students are retained in some analyses (Everett Jones & Satter, 2022; Gatewood et al., 2024).

However, findings are inconsistent regarding whether excluded students report higher or lower prevalence of suicidal ideation (Everett Jones et al., 2024; Smith et al., 2026). These four studies share three limitations: (1) studies included fewer than 1,600 AIAN students, and only one examined NHPI students; (2) single-race AIAN identification was defined in ways that excluded Hispanic students; and (3) no study has examined changes in prevalence across a transition in race-item format. The 2024 revision of the federal standards for collecting and reporting race and ethnicity data requires a combined question that permits multiple responses, with implementation required by March 2029 (Office of Management and Budget, 2024). As data systems adopt this format, changes in race measurement may introduce discontinuities in estimates of Indigenous adolescent health.

CHKS, a large repeated cross-sectional survey of California high school students, permitted a single race response through 2019–20 and multiple responses starting in 2020–21. Previous research examining suicidal ideation among AIAN high school students relied on the earlier measurement format (Sierra, 2026). This transition makes it possible to examine how changes in measurement and classification affect estimates of suicidal ideation among Indigenous adolescents.

The present study also responds to priorities identified through community-based participatory research with Indigenous youth in California. During community town halls presenting findings from earlier CHKS analysis (de la Sierra, 2026a; Sierra, 2026), youth partners affiliated with the Sacramento Native American Health Center’s Native Youth Ambassadors program questioned the use of the narrow federal race classifications and called for analyses that are inclusive of Indigenous identification across racial categories. Their recommendations informed the broader identification criteria used in this study.

This study addresses three research questions among California high school students identifying as AIAN, NHPI, or both: (1) What proportion of respondents reporting any AIAN or NHPI identity would be excluded under a single-race eligibility rule, and how does the prevalence of past-year suicidal ideation differ between excluded and retained respondents? (2) How does suicidal ideation prevalence differ between single-race and multiracial respondents within AIAN and NHPI identification, and between AIAN and NHPI respondents across identification groups? (3) To what extent does the change in observed prevalence from 2019–20 onward reflect changes in population composition under broader eligibility criteria versus changes in prevalence within a fixed single-race definition?

## Methods

### Data Source and Design

CHKS is a school-based survey administered by California school districts (CalSCHLS, n.d.). District participation is voluntary; therefore, CHKS data do not constitute a statewide probability sample. The data are Core Module responses from students in Grades 9–12 across 13 academic years (2011–12 through 2023–24). Records include pseudonymous school identifiers but no student identifiers, so respondents cannot be linked across years and the design is repeated cross-sectional. Records flagged by CHKS for response validity concerns were excluded before analysis (n = 76,184 of 6,613,697 records statewide; 1.15%) (Austin et al., 2013, p. 6).

In 2020–21, 71% (Grade 9) and 75% (Grade 11) of participating students completed the survey while receiving instruction remotely, and student response rates were 11–14 percentage points lower than in 2019–20 (Hanson & Puckett, 2021).

### Race and Ethnicity Measurement

From the 2011–12 through 2019–20 academic years, CHKS collected race and ethnicity through two separate items: (1) “Are you of Hispanic or Latino origin?” (yes or no); and (2) “What is your race?” (single response: American Indian or Alaska Native; Asian; Black or African American; Native Hawaiian or Pacific Islander; White; or Mixed [two or more races]). A separate follow-up item allowed students to select all applicable Asian and Pacific Islander subgroups (Lui et al., 2024). NHPI identity in the harmonized data came from the primary race item, not from this follow-up item.

Beginning in the 2020–21 academic year, CHKS replaced the two-item format with a combined race and ethnicity question: “What is your race or ethnicity? (Mark All That Apply.)” Response options included American Indian or Alaska Native; Asian or Asian American; Black or African American; Hispanic or Latinx; Native Hawaiian or Pacific Islander; White; and Something else. This format is consistent with the combined question required under the 2024 revision of the federal standards (Office of Management and Budget, 2024).

### Harmonization and Operational Definitions

Harmonization applied consistent eligibility criteria across the two formats. Beginning with the 2020–21 academic year, single-race identification was defined as selecting exactly one racial or ethnic response category other than Hispanic or Latinx. This approach preserves the distinction between race and Hispanic origin used in the earlier survey format. Accordingly, respondents selecting AIAN alone or AIAN together with Hispanic or Latinx were classified as AIAN alone. The same rule was applied to NHPI identification. For classification purposes, “Something else” was counted as an additional response category.

Single-race eligibility included respondents identifying as AIAN alone or NHPI alone. Any-combination eligibility included all respondents reporting AIAN or NHPI identity, either alone or alongside other racial or ethnic identities. From 2020–21 onward, the any-combination population divides into five mutually exclusive identity groups: (1) AIAN alone; (2) AIAN multiracial without NHPI; (3) AIAN and NHPI, with or without other racial or ethnic identities; (4) NHPI alone; and (5) NHPI multiracial without AIAN. These categories represent survey-based classifications rather than measures of Tribal citizenship or Indigenous political status more broadly.

### Analytic Samples

The Indigenous-specific analytic files contained 227,777 records, of which 206,482 had a nonmissing response to the outcome item. Because the race item permitted a single response before 2020–21, analytic samples from earlier years were restricted to respondents reporting AIAN or NHPI as a single race. Analyses addressing the first two research questions included records from 2020–21 through 2023–24 with any AIAN or NHPI identification and a nonmissing outcome (69,311 records from 1,140 schools). Analyses addressing the third research question additionally included 14,347 single-race records from 529 schools in 2019–20.

### Outcome

Past-year suicidal ideation was measured using the item: “During the past 12 months, did you ever seriously consider attempting suicide?” Item wording remained consistent across all 13 survey years. Responses were coded as 1 (yes) or 0 (no).

### Statistical Analysis

For the first two research questions, the estimates were the proportion of respondents with any AIAN or NHPI identification who would be excluded under the single-race eligibility criteria and the prevalence of past-year suicidal ideation among retained and excluded respondents. Between-group differences were quantified using the prevalence difference (excluded minus retained, expressed in percentage points) and prevalence ratio (excluded divided by retained). Prevalence estimates for each of the five mutually exclusive identity groups supported contrasts between: (1) multiracial and single-race respondents within AIAN identification, excluding respondents who also identified as NHPI; (2) multiracial and single-race respondents within NHPI identification, excluding respondents who also identified as AIAN; (3) respondents identifying as both AIAN and NHPI and, separately, those identifying as AIAN alone and NHPI alone; and (4) NHPI and AIAN respondents within single-race and multiracial groups.

For the third research question, an additive decomposition (Kitagawa, 1955) partitioned the change in observed prevalence between 2019–20 and each subsequent survey year *t* into period and composition components:

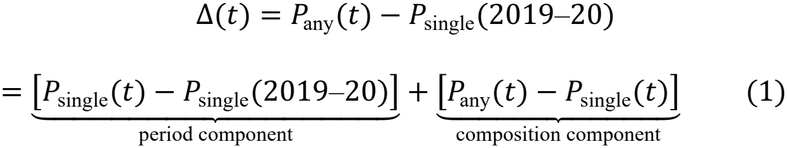

Here, *P*_any_(*t*) and *P*_single_(*t*) denote prevalence estimates under any-combination and single-race eligibility criteria, respectively, in survey year *t*. The period component quantifies the change in prevalence under the single-race eligibility criteria relative to 2019–20, whereas the composition component quantifies the difference in prevalence between eligibility criteria within year *t*. The decomposition is an accounting identity and does not establish causal effects.

Because single-race identification was measured using different item formats before and after the transition, the period component may also reflect changes in race and ethnicity measurement. The 2020–21 estimate may also reflect remote administration and lower response rates that year. A school-cluster bootstrap with 2,000 replicates provided 95% confidence intervals (CIs).

Schools were resampled with replacement to retain all records from each selected school across survey years and to preserve within-school dependence over time. Intervals used the 2.5th and 97.5th percentiles of the bootstrap distributions. All prevalence contrasts and decomposition components were calculated using shared bootstrap replicates. Confidence intervals were not adjusted for multiple comparisons.

Primary estimates were unweighted. Although CHKS provides school- and classroom-level sampling weights, weights equaled 1 for more than 98% of records in the years for which they were available, were unavailable in 2022–23, and did not account for voluntary district participation. Weighted estimates are reported as a sensitivity analysis in Supplementary Table S1.

Data harmonization was performed using Stata 19 (StataCorp). Statistical analyses were conducted in Python 3.14.6 using NumPy 2.4.6 and pandas 2.3.3 (de la Sierra, 2026c). Claude Opus 5.5 and Claude Fable 5.2 (Anthropic, accessed through Claude Code) were used, under the first author’s direction, to extend and review the analysis code (see Acknowledgements). Computational verification procedures included input checksum validation and exact reproduction of the parent study’s point estimates (de la Sierra, 2026b).

### Sensitivity Analysis

Two further sensitivity analyses used records rebuilt from the raw survey files, which, under the primary rule, reproduced all primary counts and confidence intervals exactly. The first did not count “Something else” as a racial response, so respondents selecting AIAN or NHPI alongside only “Something else” were classified as single-race. The second omitted respondents selecting all six response options other than Hispanic or Latinx, a pattern that may indicate non-serious responding. The primary rule classified all of these respondents as AIAN and NHPI. Results are reported in Supplementary Tables S2 and S3.

### Registration

The parent project’s analysis plan was registered on the Open Science Framework (registration rky9j) (de la Sierra, 2026b). The questions addressed in the present study were not included in the registered analysis plan. All analyses reported here are exploratory.

### Community Governance and Ethics

This study follows the Indigenous Computational Approach (de la Sierra, 2026a). The Sacramento Native American Health Center, an Urban Indian Health Organization, and its Native Youth Ambassadors serve as community governance partners. Youth partners’ recommendations to examine Indigenous identification beyond conventional federal racial classifications informed the operational definitions used in this study. This youth advisory work has since grown into the statewide IndigiCouncil Youth Research Partners of the IndigiText Project, whose members include two coauthors of this manuscript. Findings are being disseminated to Indigenous communities through community reports developed in collaboration with the California Consortium for Urban Indian Health and the California Rural Indian Health Board.

The Johns Hopkins Bloomberg School of Public Health Institutional Review Board determined that the study was exempt (JHSPH: 32830). The data use agreement permits only aggregate reporting. As such, no individual students, schools, or districts are identified. Reporting follows the Strengthening the Reporting of Observational Studies in Epidemiology (STROBE) guidelines for cross-sectional studies (von Elm et al., 2007).

## Results

### Sample

The analytic files contained 206,482 records with a nonmissing outcome across 13 survey administrations, of which 38,460 (18.63%) indicated past-year suicidal ideation (Table 1).

**Table 1.** Sample sizes, exclusion under single-race eligibility criteria, and prevalence of past-year suicidal ideation by survey year, 2011–12 through 2023–24.

| Survey year | Records, n | Observed prevalence, % | Excluded under single-race eligibility, % (95% CI) | Prevalence among retained, % | Prevalence among excluded, % | Prevalence difference, pp (95% CI) |
|---|---|---|---|---|---|---|
| 2011–12 | 14,331 | 20.55 | — | 20.55 | — | — |
| 2012–13 | 11,126 | 20.91 | — | 20.91 | — | — |
| 2013–14 | 19,244 | 20.47 | — | 20.47 | — | — |
| 2014–15 | 10,706 | 19.16 | — | 19.16 | — | — |
| 2015–16 | 17,019 | 17.37 | — | 17.37 | — | — |
| 2016–17 | 15,033 | 15.85 | — | 15.85 | — | — |
| 2017–18 | 19,954 | 17.40 | — | 17.40 | — | — |
| 2018–19 | 15,411 | 15.59 | — | 15.59 | — | — |
| 2019–20 | 14,347 | 14.93 | — | 14.93 | — | — |
| 2020–21 | 12,243 | 21.33 | 63.8 (60.3–66.8) | 17.88 | 23.28 | 5.40 (3.39–7.13) |
| 2021–22 | 20,112 | 22.45 | 66.4 (65.0–67.7) | 17.85 | 24.78 | 6.93 (5.79–8.14) |
| 2022–23 | 16,764 | 20.20 | 65.7 (63.8–67.4) | 15.97 | 22.41 | 6.44 (5.25–7.68) |
| 2023–24 | 20,192 | 16.48 | 66.9 (65.4–68.1) | 13.18 | 18.12 | 4.94 (3.90–6.04) |

*Note*. Through 2019–20, the primary race item permitted a single response, and the analytic samples were restricted to respondents reporting AIAN or NHPI as a single race. Beginning in 2020–21, the analytic samples included respondents with any AIAN or NHPI identification. Observed prevalence therefore refers to single-race eligibility through 2019–20 and any-combination eligibility from 2020–21 onward. Prevalence differences were calculated as excluded minus retained. All estimates are unweighted, and 95% confidence intervals were estimated using 2,000 school-cluster bootstrap replicates. AIAN = American Indian or Alaska Native; NHPI = Native Hawaiian or Pacific Islander; CI = confidence interval; pp = percentage points.

Among single-race AIAN and NHPI respondents, observed prevalence declined overall from 20.55% in 2011–12 to 14.93% in 2019–20. In 2020–21, prevalence under any-combination eligibility criteria was 21.33% (Figure 1). Of the 69,311 student records from 2020–21 through 2023–24, 13,842 (19.97%; 95% CI: 19.52–20.41) indicated past-year suicidal ideation. Most respondents were in Grades 9 (46.9%) and 11 (39.4%).

**Figure 1.**
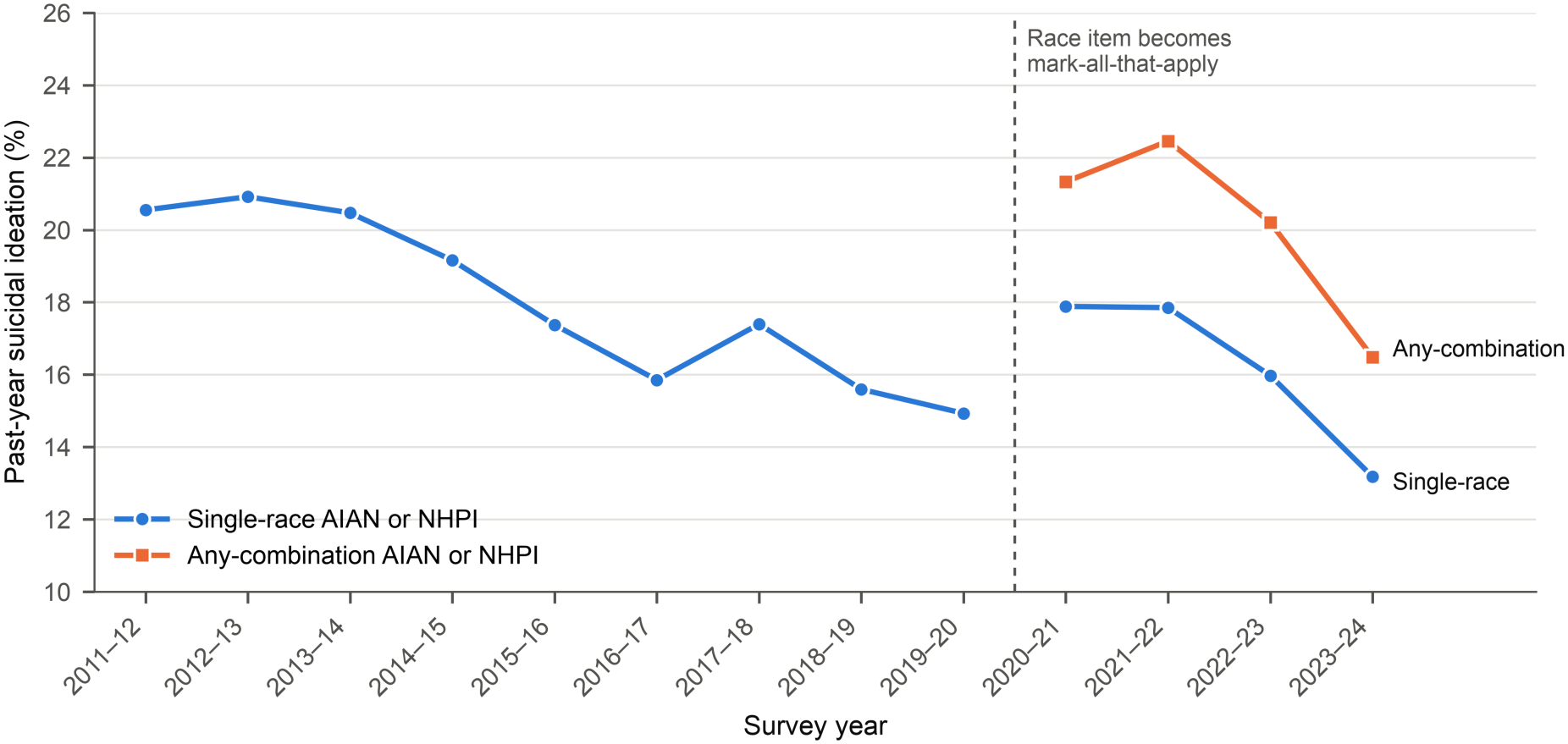
Observed prevalence of past-year suicidal ideation by survey year and eligibility definition, California Healthy Kids Survey, 2011–12 through 2023–24. *Note*. Blue circles represent single-race eligibility, and orange squares represent any-combination eligibility. The vertical dashed line indicates the 2020–21 transition from a single-response race item to a combined race and ethnicity item permitting multiple responses. The single-race series is discontinuous at this transition to reflect differences in measurement format. Before 2020–21, the primary race item did not permit explicit reporting of multiple racial identities. All estimates are unweighted. Corresponding estimates are reported in Table 1.

### Exclusion Under Single-Race Eligibility

Single-race eligibility criteria would retain 23,636 of these records and exclude 45,675 (65.9%; 95% CI: 64.5–67.2). AIAN-alone respondents accounted for 37.7% of the 40,780 records with any AIAN identification, while NHPI-alone respondents accounted for 25.3% of the 32,700 records with any NHPI identification. Respondents identifying as both AIAN and NHPI were included in both denominators.

The prevalence of past-year suicidal ideation was higher among excluded respondents (21.99%; 95% CI: 21.47–22.48) than among retained respondents (16.08%; 95% CI: 15.51–16.63). The prevalence difference was 5.91 percentage points (95% CI: 5.24–6.59), and the prevalence ratio was 1.37 (95% CI: 1.32–1.42). This pattern held in all four recent survey years, with annual prevalence differences of 4.94 to 6.93 percentage points, all with 95% CIs excluding zero (Table 1). The proportion of excluded respondents ranged from 63.8% in 2020–21 to 66.9% in 2023–24.

### Identity Groups

The prevalence of past-year suicidal ideation was higher among multiracial respondents than among single-race respondents within both AIAN and NHPI groups (Table 2; Table 3).

**Table 2.**
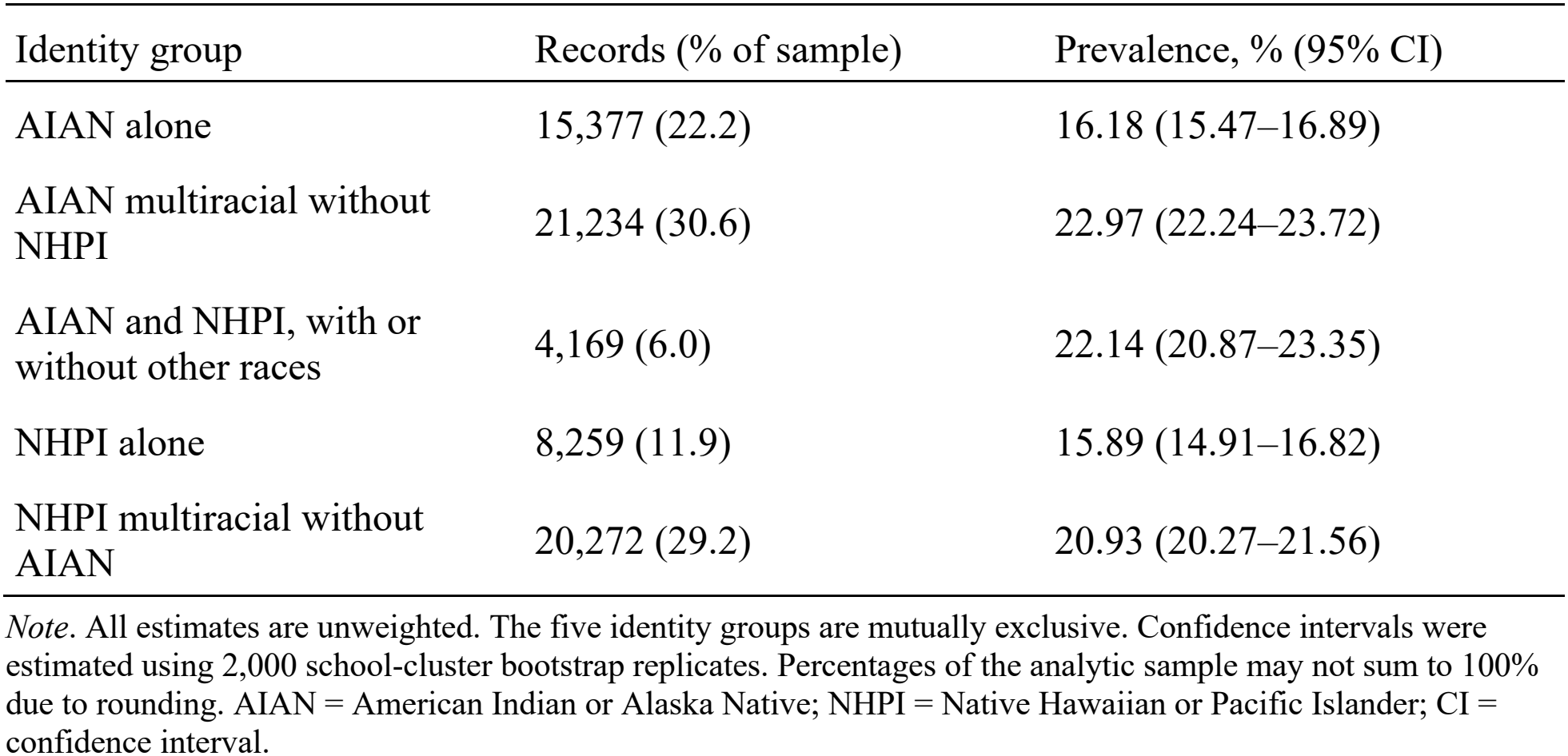
Prevalence of past-year suicidal ideation across five mutually exclusive identity groups, 2020–21 through 2023–24.

**Table 3.** Prevalence differences across five mutually exclusive identity groups, 2020–21 through 2023–24.

| Comparison across identity groups | Prevalence difference, pp (95% CI) |
|---|---|
| AIAN multiracial without NHPI minus AIAN alone | 6.79 (5.85–7.75) |
| NHPI multiracial without AIAN minus NHPI alone | 5.04 (3.99–6.06) |
| AIAN and NHPI minus AIAN alone | 5.96 (4.58–7.35) |
| AIAN and NHPI minus NHPI alone | 6.25 (4.71–7.80) |
| NHPI minus AIAN, single-race | −0.29 (−1.52 to 0.82) |
| NHPI multiracial without AIAN minus AIAN multiracial without NHPI | −2.04 (−2.96 to −1.17) |

*Note*. All estimates are unweighted. Prevalence differences were calculated from the group prevalences in Table 2. Confidence intervals were estimated using 2,000 school-cluster bootstrap replicates, with all contrasts calculated using shared replicates. AIAN = American Indian or Alaska Native; NHPI = Native Hawaiian or Pacific Islander; CI = confidence interval; pp = percentage points.

Compared with AIAN-alone respondents, prevalence was 6.79 percentage points higher among multiracial AIAN respondents without NHPI identification (95% CI: 5.85–7.75). Compared with NHPI-alone respondents, prevalence was 5.04 percentage points higher among multiracial NHPI respondents without AIAN identification (95% CI: 3.99–6.06). Respondents identifying as both AIAN and NHPI comprised 6.0% of the analytic sample (see Supplementary Table S3) and had a prevalence 5.96 and 6.25 percentage points higher than that of AIAN-alone (95% CI: 4.58–7.35) and NHPI-alone respondents (95% CI: 4.71–7.80), respectively.

Among single-race respondents, prevalence was 16.18% for AIAN-alone and 15.89% for NHPI-alone respondents (prevalence difference: −0.29 percentage points; 95% CI: −1.52 to 0.82). Among multiracial respondents, excluding those identifying as both AIAN and NHPI, the prevalence of past-year suicidal ideation was lower among NHPI respondents than among AIAN respondents (prevalence difference: −2.04 percentage points; 95% CI: −2.96 to −1.17).

### Change in Observed Prevalence After the Race-Item Change

Observed prevalence of past-year suicidal ideation was 6.40 percentage points higher in 2020–21 than in 2019–20 (95% CI: 5.19–7.54; Figure 2). The composition component of this difference was 3.44 percentage points (95% CI: 2.23–4.48), and the period component was 2.95 percentage points (95% CI: 1.53–4.40). The composition component remained positive across subsequent survey years, at 4.60 percentage points in 2021–22 (95% CI: 3.85–5.40), 4.23 in 2022–23 (95% CI: 3.46–5.02), and 3.30 in 2023–24 (95% CI: 2.61–4.03). In contrast, the period component declined from 2.92 percentage points in 2021–22 (95% CI: 1.40–4.39) to 1.04 in 2022–23 (95% CI: −0.36 to 2.37) and −1.75 in 2023–24 (95% CI: −3.28 to −0.29).

**Figure 2.**
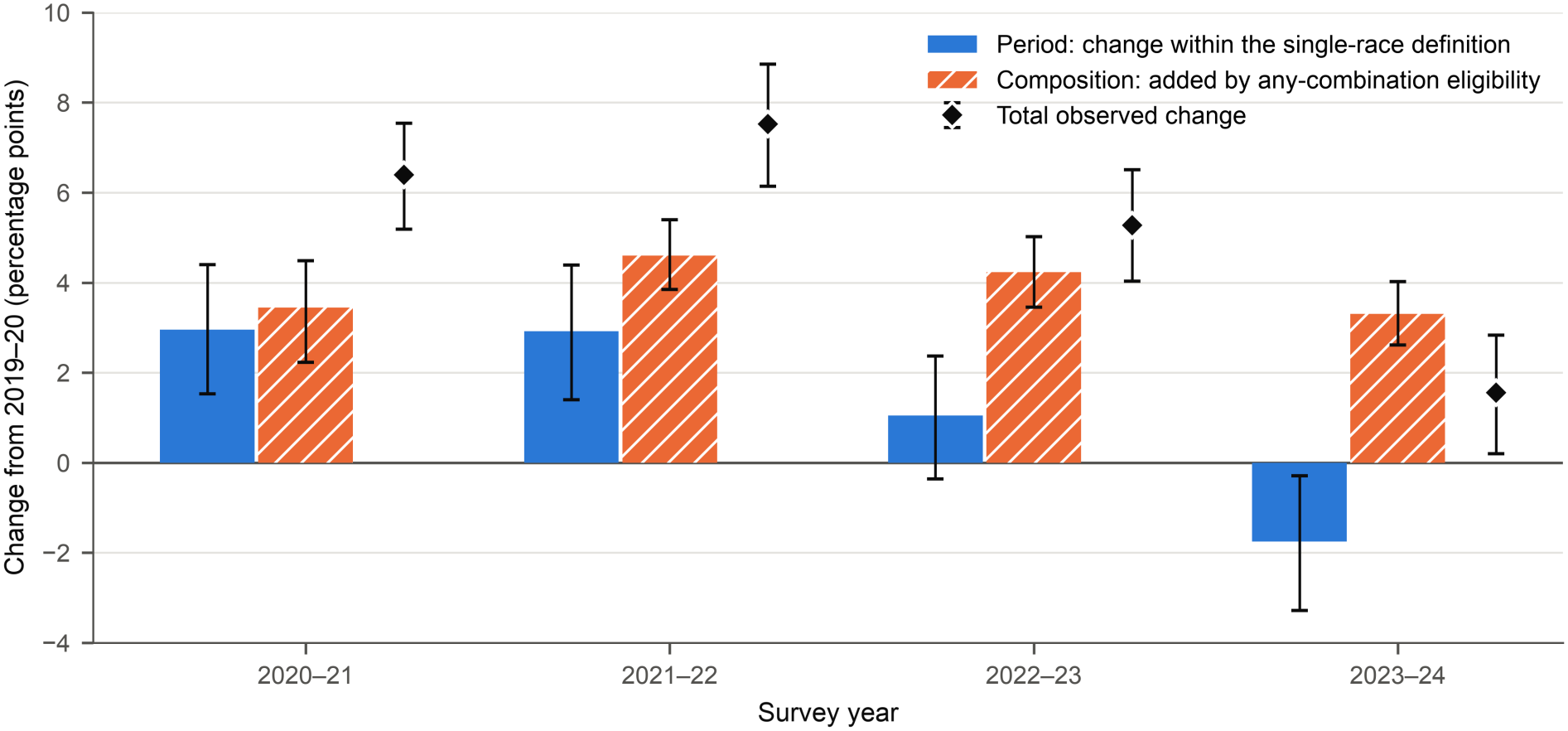
Decomposition of changes in the observed prevalence of past-year suicidal ideation relative to 2019–20. *Note*. The period component (blue) represents the change in prevalence under single-race eligibility criteria relative to 2019–20. The composition component (orange, hatched) represents the difference in prevalence between any-combination and single-race eligibility criteria within each survey year. The total observed change (black diamond) is the sum of the two components. All estimates are expressed in percentage points. Error bars represent 95% confidence intervals estimated using 2,000 school-cluster bootstrap replicates. Components may not sum to the total because of rounding.

In 2023–24, observed prevalence under any-combination eligibility criteria was 1.55 percentage points higher than prevalence under single-race eligibility criteria in 2019–20 (95% CI: 0.20–2.83). However, prevalence under single-race eligibility criteria was 1.75 percentage points lower than in 2019–20. The positive composition component of 3.30 percentage points exceeded the magnitude of the total observed change.

### Sensitivity Analyses

Across the three survey years with sampling weights, the prevalence difference between excluded and retained respondents was 5.74 percentage points in the unweighted analysis and 5.60 percentage points in the weighted analysis (95% CI: 4.72–6.46; Supplementary Table S1).

When “Something else” was not counted as an additional racial response category, 1,206 of the 45,675 excluded records (2.6%) were reclassified into the single-race groups (Supplementary Table S2). The proportion of excluded respondents decreased to 64.2% (95% CI: 62.7–65.5). The prevalence difference between excluded and retained respondents decreased by 0.14 percentage points (95% CI for the change: −0.32 to 0.03), from 5.91 to 5.77 percentage points (95% CI: 5.08–6.43). Prevalence differences between multiracial and single-race respondents within the AIAN and NHPI groups changed by less than 0.2 percentage points. In 2023–24, the composition component remained larger than the total observed change in prevalence (3.22 percentage points; 95% CI: 2.54–3.90).

Omitting the 1,538 records that selected all six racial response options (36.9% of the 4,169 records identifying as both AIAN and NHPI) reduced the proportion of excluded respondents to 65.1% and changed the prevalence difference from 5.91 to 5.97 percentage points (95% CI: 5.30–6.66), while prevalence among respondents identifying as both AIAN and NHPI increased from 22.14% to 23.34% (Supplementary Table S3).

## Discussion

Restricting eligibility to respondents identifying as AIAN alone or NHPI alone would exclude 65.9% of respondents reporting AIAN or NHPI identification in CHKS from 2020–21 through 2023–24. The prevalence of past-year suicidal ideation was 5.91 percentage points higher among excluded respondents, with higher prevalence observed across all four recent survey years and within both AIAN and NHPI populations. Broader eligibility criteria also reversed the direction of the observed change in prevalence between 2019–20 and 2023–24.

### Representation of Indigenous Populations and Suicidal Ideation Prevalence

The underrepresentation of Indigenous respondents under single-race eligibility criteria is consistent with findings from national adolescent health surveillance. In the 2021 YRBS data, only 18% of respondents reporting AIAN identification were retained in the computed AIAN race category (Gatewood et al., 2024). However, this classification also excludes Hispanic or Latinx respondents who identify as AIAN alone. Under criteria closer to those of the present study, 49.4% of respondents reporting AIAN identification in the 2021 YRBS would have been classified as AIAN alone (Gatewood et al., 2024), compared with 37.7% in CHKS. Similar consequences of racial and ethnic classification decisions have been documented in studies of AIAN mortality in Washington State and self-harm among Māori adolescents in Aotearoa New Zealand (Joshi & Warren-Mears, 2019; Yao et al., 2022).

The higher prevalence of suicidal ideation among multiracial AIAN and NHPI respondents is consistent with several previous studies (Lui et al., 2024; Oh et al., 2024; Smith et al., 2026; Wiglesworth et al., 2022). However, analyses of national YRBS data have reported similar or higher prevalence among single-race AIAN respondents compared with multiracial or multiethnic AIAN respondents (Everett Jones et al., 2024; Everett Jones & Satter, 2022).

Differences in operational definitions may partially explain these findings. Both Everett Jones analyses classified Hispanic AIAN-alone respondents as multiracial or multiethnic, whereas the present study classified these respondents as AIAN alone. Geographic coverage, sampling design, and precision also differ across studies.

Exclusion under single-race eligibility criteria does not necessarily arise from racial misclassification. Respondents in the present study explicitly reported AIAN or NHPI identification but would have been excluded because they also reported another racial identity. Improved data collection may therefore not improve the representation of Indigenous populations unless the way these data are classified, aggregated, and reported also changes.

### Implications for Temporal Comparability

The 1.55 percentage-point increase between 2019–20 and 2023–24 became a 1.75 percentage-point decrease when single-race eligibility criteria were applied in both years. Without accounting for changes in racial and ethnic classification, researchers may interpret differences in the composition of analytical populations as changes in population health.

Differences in measurement formats limit temporal comparability even when single-race eligibility criteria are applied consistently. In a YRBS field test, only 13 of 26 respondents who selected AIAN on a single-response race item selected AIAN alone on a multiple-response item (Brener et al., 2003). Changes in CHKS administration and response rates during the COVID-19 pandemic further complicate these comparisons (Hanson & Puckett, 2021). Consequently, the period component of the decomposition cannot be interpreted exclusively as a change in suicidal ideation prevalence.

Methods for bridging racial classifications across measurement formats may require information about primary racial identification that is unavailable in CHKS (Schenker & Parker, 2003). Reporting prevalence under both eligibility definitions offers a more transparent alternative.

### Implications for Surveillance and Indigenous Data Sovereignty

The 2024 revision of federal standards for racial and ethnic data collection requires a combined question permitting multiple responses and emphasizes equitable reporting of racial and ethnic categories (Office of Management and Budget, 2024). Changes in measurement formats may themselves influence how respondents report their identities (Flores et al., 2024). CHKS data since the 2020–21 change show consequences of classification decisions that other surveillance systems may encounter.

These findings support three recommendations for surveillance systems: (1) report prevalence estimates under both single-race and any-combination eligibility criteria; (2) explicitly represent respondents identifying as both AIAN and NHPI, where sample sizes and confidentiality requirements permit, with checks for records selecting every option; and (3) document changes in racial and ethnic measurement and classification procedures.

The research questions were informed by Indigenous youth, whose recommendations shaped methodological decisions with measurable epidemiological consequences. Consistent with principles of Indigenous Data Sovereignty, Indigenous communities must maintain authority over how data about their populations are classified, aggregated, interpreted, and reported (Carroll et al., 2020).

Although broader eligibility criteria improve population representation, they do not resolve the historical and contemporary limitations of racial classification (Gartner et al., 2023; Morey et al., 2022; Sasa & Yellow Horse, 2022). Federal racial categories do not necessarily capture Tribal citizenship or Indigenous political status (Gartner et al., 2021). For example, CHKS response categories did not permit separate identification of Indigenous peoples of Latin America, whose inclusion the youth partners identified as important.

### Limitations

First, CHKS data describe students attending participating California schools rather than a statewide probability sample. Second, the identity groups represent operational classifications rather than comprehensive measures of Indigenous identity. Third, past-year suicidal ideation was measured using a single self-reported survey item, and findings should not be generalized to other suicide-related outcomes. Finally, the analyses were descriptive and were not designed to identify mechanisms underlying prevalence differences. All analyses were exploratory (see Registration).

## Conclusion

Decisions about racial and ethnic classification have consequences for population representation, prevalence estimation, and temporal comparability in Indigenous population health. Surveillance systems can make these consequences visible by reporting prevalence estimates under both single-race and any-combination eligibility criteria and documenting changes in measurement and classification procedures. Public health systems must honor Indigenous Data Sovereignty, under which Indigenous communities exercise authority over how their populations are defined and represented in population health monitoring.

## Supporting information

Supplementary Tables S1-S3 and STROBE checklist

## Data Availability

The data supporting the findings of this study were obtained from WestEd and the California Department of Education under a data use agreement that restricts the redistribution of individual-level survey records and permits aggregate reporting only. Researchers interested in accessing the California Healthy Kids Survey data should contact WestEd and the California Department of Education. Analytical code and aggregate results are available at https://github.com/vqsierra/IWFP2.

## Acknowledgements

Lios em chiokoe uttessia (“Thank you”). The authors thank the Sacramento Native American Health Center and its Native Youth Ambassadors for their contributions to the formulation of the research questions and for their continued partnership in the Indigenous Wholistic Factors Project. The authors also thank WestEd and the California Department of Education for facilitating access to the California Healthy Kids Survey data. The first author wrote the initial analysis code. The first author then used Claude Opus 5.5 and Claude Fable 5.2 (Anthropic) between October and December 2026 to extend and review that code and to revise and copyedit the manuscript. The first author reviewed all code and text line by line, and computational checks, including exact reproduction of the parent study’s estimates, verified the outputs. The authors take full responsibility for this work.

## Ethical Standards

The authors assert that all procedures contributing to this work comply with the ethical standards of the relevant national and institutional committees on human experimentation and with the Helsinki Declaration of 1975, as revised in 2000. This study was determined to be exempt from human subjects research review by the Johns Hopkins Bloomberg School of Public Health Institutional Review Board (JHSPH: 32830).

## Author Note

This preprint has not been peer reviewed.

