## Supplementary Tables S1-S3 and STROBE checklist for "Examining the Implications of Racial and Ethnic Classification for Estimates of Suicidal Ideation Among Indigenous High School Students in California"

This preprint has not been peer reviewed.

**Table S1.** Unweighted and weighted estimates for the survey years with CHKS sampling weights.

#### A. Exclusion under single-race eligibility and prevalence of past-year suicidal ideation

| Survey year | Estimate | Excluded under single-race eligibility, % (95% CI) | Prevalence among retained, % (95% CI) | Prevalence among excluded, % (95% CI) | Prevalence difference, pp (95% CI) |
| --- | --- | --- | --- | --- | --- |
| 2020–21 | Unweighted | 63.8 (60.3–66.8) | 17.88 (16.38–19.62) | 23.28 (22.18–24.39) | 5.40 (3.39–7.13) |
| | Weighted | 63.5 (60.2–66.5) | 18.85 (16.98–21.15) | 23.16 (22.00–24.35) | 4.31 (1.82–6.39) |
| 2021–22 | Unweighted | 66.4 (65.0–67.7) | 17.85 (16.93–18.80) | 24.78 (23.97–25.59) | 6.93 (5.79–8.14) |
| | Weighted | 65.8 (64.3–67.2) | 17.58 (16.54–18.63) | 25.03 (24.17–25.93) | 7.44 (6.19–8.80) |
| 2023–24 | Unweighted | 66.9 (65.4–68.1) | 13.18 (12.27–14.07) | 18.12 (17.41–18.86) | 4.94 (3.90–6.04) |
| | Weighted | 66.8 (65.4–68.1) | 13.25 (12.34–14.13) | 18.04 (17.30–18.78) | 4.79 (3.72–5.90) |
| Three years pooled | Unweighted | — | — | — | 5.74 (4.98–6.51) |
| | Weighted | 65.7 (64.3–67.0) | 16.32 (15.59–17.09) | 21.91 (21.35–22.49) | 5.60 (4.72–6.46) |

#### B. Decomposition of the change in observed prevalence from 2019–20, percentage points (95% CI)

| Survey year | Estimate | Period component | Composition component | Total change |
| --- | --- | --- | --- | --- |
| 2020–21 | Unweighted | 2.95 (1.53–4.40) | 3.44 (2.23–4.48) | 6.40 (5.19–7.54) |
| | Weighted | 3.90 (2.09–5.97) | 2.74 (1.17–4.02) | 6.63 (5.29–7.88) |
| 2021–22 | Unweighted | 2.92 (1.40–4.39) | 4.60 (3.85–5.40) | 7.52 (6.14–8.85) |
| | Weighted | 2.63 (0.97–4.14) | 4.90 (4.07–5.79) | 7.53 (6.12–8.92) |
| 2023–24 | Unweighted | −1.75 (−3.28 to −0.29) | 3.30 (2.61–4.03) | 1.55 (0.20–2.83) |
| | Weighted | −1.70 (−3.21 to −0.23) | 3.20 (2.48–3.94) | 1.50 (0.15–2.80) |

*Note.* CHKS provides school and classroom sampling weights; the weight used is the school sampling weight, otherwise the classroom sampling weight. Weights were not available in 2022–23, so that year is omitted. Share of records with a weight: 2020–21, 100.0%; 2021–22, 100.0%; 2023–24, 99.7%. The weights correct for sampling within schools only, not for voluntary district participation. Weighted estimates use only records with a weight. The pooled row combines the three weighted years; its unweighted exclusion share and prevalences were not computed separately (—). Weighted decomposition components use weighted prevalence in both the survey year and 2019–20. Confidence intervals: 2,000 school-cluster bootstrap replicates (percentile method), shared across estimates. CI = confidence interval; pp = percentage points.

In 2020–21 the weighted prevalence difference (4.31 pp; 95% CI 1.82–6.39) was smaller than the unweighted difference (5.40 pp; 95% CI 3.39–7.13); both were positive. Pooled over the three weighted years, the weighted and unweighted differences were similar (5.60 and 5.74 pp).

**Table S2.** Sensitivity of the main estimates to how the “Something else” response is counted, 2020–21 through 2023–24.

### A. Records excluded under single-race eligibility only because “Something else” was also selected

| Identification | Group | Records, n | Excluded records, n | Share of excluded records, % | Prevalence of past-year suicidal ideation, % |
| --- | --- | --- | --- | --- | --- |
| AIAN, including AIAN and NHPI | All | 863 | 25,403 | 3.4 | 20.9 |
| | Also selected Hispanic or Latinx | 483 | 25,403 | 1.9 | 23.6 |
| | Did not select Hispanic or Latinx | 380 | 25,403 | 1.5 | 17.4 |
| NHPI without AIAN | All | 343 | 20,272 | 1.7 | 18.1 |
| | Also selected Hispanic or Latinx | 123 | 20,272 | 0.6 | 13.0 |
| | Did not select Hispanic or Latinx | 220 | 20,272 | 1.1 | 20.9 |
| AIAN or NHPI | All | 1,206 | 45,675 | 2.6 | 20.1 |
| | Also selected Hispanic or Latinx | 606 | 45,675 | 1.3 | 21.5 |
| | Did not select Hispanic or Latinx | 600 | 45,675 | 1.3 | 18.7 |

### B. Main estimates under the two classification rules

| Estimate | Rule A: “Something else” counted (main analysis) | Rule B: “Something else” not counted | Rule B minus rule A |
| --- | --- | --- | --- |
| Excluded under single-race eligibility, % | 65.9 (64.5–67.2) | 64.2 (62.7–65.5) | −1.74 (−1.85 to −1.63) |
| Prevalence among retained, % | 16.08 (15.51–16.63) | 16.27 (15.70–16.85) | 0.19 (0.08–0.31) |
| Prevalence among excluded, % | 21.99 (21.47–22.48) | 22.04 (21.52–22.54) | 0.05 (−0.01 to 0.11) |
| Prevalence difference, excluded minus retained, pp | 5.91 (5.24–6.59) | 5.77 (5.08–6.43) | −0.14 (−0.32 to 0.03) |
| Prevalence ratio, excluded to retained | 1.37 (1.32–1.42) | 1.35 (1.30–1.41) | −0.0131 (−0.0269 to −0.0003) |
| AIAN multiracial without NHPI minus AIAN alone, pp | 6.79 (5.85–7.75) | 6.63 (5.68–7.58) | −0.16 (−0.43 to 0.09) |
| NHPI multiracial without AIAN minus NHPI alone, pp | 5.04 (3.99–6.06) | 5.00 (3.96–6.02) | −0.04 (−0.26 to 0.19) |
| AIAN and NHPI minus AIAN alone, pp | 5.96 (4.58–7.35) | 5.71 (4.29–7.12) | −0.25 (−0.41 to −0.11) |
| Period component, 2023–24, pp | −1.75 (−3.28 to −0.29) | −1.67 (−3.20 to −0.25) | 0.08 (−0.11 to 0.28) |
| Composition component, 2023–24, pp | 3.30 (2.61–4.03) | 3.22 (2.54–3.90) | −0.08 (−0.28 to 0.11) |
| AIAN alone among records with any AIAN identification, % | 37.7 (15,377 of 40,780) | 39.8 (16,240 of 40,780) | — |

*Note.* Under rule A, the rule used throughout the article, “Something else” counts as an additional racial or ethnic response, so a student who selected AIAN or NHPI and “Something else” is multiracial and excluded under single-race eligibility. Under rule B it is not counted, so that student is classified as AIAN alone or NHPI alone. Estimates for rule B come from the 2020–21 to 2023–24 records rebuilt from the raw CHKS files; applied with rule A, the rebuilt records reproduced every count and every confidence interval of the main analysis exactly. Confidence intervals: 2,000 school-cluster bootstrap replicates, shared between the two rules, so the differences have their own intervals. The counts for the AIAN-alone share are those of Table 2 of the article (15,377 AIAN alone, 21,234 AIAN multiracial without NHPI, 4,169 AIAN and NHPI). In Panel A, records identifying as both AIAN and NHPI are counted in the AIAN rows only, so the AIAN and NHPI rows add up to the “AIAN or NHPI” rows. Cells with fewer than 11 records would be suppressed; none are. AIAN = American Indian or Alaska Native; NHPI = Native Hawaiian or Pacific Islander; CI = confidence interval; pp = percentage points.

**Table S3.** Sensitivity of the main estimates to records selecting all six racial response options, 2020–21 through 2023–24.

#### A. Records selecting all six racial response options among respondents identifying as both AIAN and NHPI

| Survey year | AIAN and NHPI records, n | Selected all six options, n | Share of AIAN and NHPI records, % | Prevalence, all six options, % | Prevalence, other AIAN and NHPI records, % |
| --- | --- | --- | --- | --- | --- |
| 2020–21 | 547 | 135 | 24.7 | 18.5 | 25.7 |
| 2021–22 | 1,094 | 381 | 34.8 | 20.5 | 27.2 |
| 2022–23 | 1,077 | 428 | 39.7 | 20.3 | 23.4 |
| 2023–24 | 1,451 | 594 | 40.9 | 20.0 | 18.9 |
| Four years pooled | 4,169 | 1,538 | 36.9 | 20.1 | 23.3 |

#### B. Main estimates with and without these records

| Estimate | All records (main analysis) | Without records selecting all six options | Difference (without minus all) |
| --- | --- | --- | --- |
| Records with any AIAN or NHPI identification, n | 69,311 | 67,773 | −1,538 |
| Excluded under single-race eligibility, % | 65.9 (64.5–67.2) | 65.1 (63.7–66.5) | −0.774 (−0.830 to −0.718) |
| Prevalence among excluded, % | 21.99 (21.47–22.48) | 22.05 (21.51–22.55) | 0.066 (−0.005 to 0.133) |
| Prevalence difference, excluded minus retained, pp | 5.91 (5.24–6.59) | 5.97 (5.30–6.66) | 0.066 (−0.005 to 0.133) |
| Prevalence ratio, excluded to retained | 1.37 (1.32–1.42) | 1.37 (1.32–1.43) | 0.0041 (−0.0003 to 0.0084) |
| Prevalence, AIAN and NHPI, % | 22.14 (20.87–23.35) | 23.34 (21.69–24.80) | 1.198 (0.156–2.180) |
| AIAN and NHPI minus AIAN alone, pp | 5.96 (4.58–7.35) | 7.16 (5.45–8.83) | 1.198 (0.156–2.180) |
| AIAN and NHPI minus NHPI alone, pp | 6.25 (4.71–7.80) | 7.45 (5.57–9.20) | 1.198 (0.156–2.180) |
| Composition component, 2023–24, pp | 3.30 (2.61–4.03) | 3.20 (2.51–3.93) | −0.108 (−0.215 to −0.002) |
| Total observed change, 2023–24, pp | 1.55 (0.20–2.83) | 1.44 (0.10–2.73) | −0.108 (−0.215 to −0.002) |

*Note.* From 2020–21, the classification rule counts every racial response option a student selects (AIAN; Asian or Asian American; Black or African American; Native Hawaiian or Pacific Islander; White; Something else), so a student who selected all six is classified as AIAN and NHPI. Selecting every option may indicate non-serious responding. Across the four years, 98.7% of the records selecting all six options also selected Hispanic or Latinx. The table omits this share by year because, in each year, fewer than 11 of these records left Hispanic or Latinx unselected, and counts under 11 are omitted to protect students’ privacy. Omitting these records leaves the retained (single-race) group, the other multiracial groups and the period component unchanged; only estimates that include the AIAN and NHPI group change. Estimates come from the 2020–21 to 2023–24 records rebuilt from the raw CHKS files (as in Table S2); applied with all records, they reproduced every count and confidence interval of the main analysis exactly. The contrast “AIAN and NHPI minus NHPI alone”, reported in Table 3 of the article, was computed from the rebuilt records. Confidence intervals: 2,000 school-cluster bootstrap replicates, shared between the two analyses, so the differences have their own intervals; differences between percentages are in percentage points and are shown to three decimals (four for the ratio) because some interval bounds are close to zero. AIAN = American Indian or Alaska Native; NHPI = Native Hawaiian or Pacific Islander; CI = confidence interval; pp = percentage points.

**STROBE checklist** for cross-sectional studies (von Elm et al., 2007).

| Section and item | No. | Recommendation | Where reported |
| --- | --- | --- | --- |
| Title and abstract | 1 | (a) Indicate the study’s design with a commonly used term in the title or the abstract | Abstract, Methods (“repeated cross-sectional data”) |
| | | (b) Provide in the abstract an informative and balanced summary of what was done and what was found | Abstract |
| **Introduction** | | | |
| Background/rationale | 2 | Explain the scientific background and rationale for the investigation being reported | Introduction, paragraphs 1–5 |
| Objectives | 3 | State specific objectives, including any prespecified hypotheses | Introduction, final paragraph (three research questions; no prespecified hypotheses, see Registration) |
| **Methods** | | | |
| Study design | 4 | Present key elements of study design early in the paper | Methods, Data source and design |
| Setting | 5 | Describe the setting, locations, and relevant dates, including periods of recruitment, exposure, follow-up, and data collection | Methods, Data source and design; Race and ethnicity measurement |
| Participants | 6 | (a) Give the eligibility criteria, and the sources and methods of selection of participants | Methods, Data source and design; Harmonization and operational definitions; Analytic samples |
| Variables | 7 | Clearly define all outcomes, exposures, predictors, potential confounders, and effect modifiers. Give diagnostic criteria, if applicable | Methods, Harmonization and operational definitions (eligibility definitions, five identity groups); Outcome |
| Data sources/measurement | 8 | For each variable of interest, give sources of data and details of methods of assessment (measurement). Describe comparability of assessment methods if there is more than one group | Methods, Race and ethnicity measurement; Harmonization and operational definitions; Outcome |
| Bias | 9 | Describe any efforts to address potential sources of bias | Methods, Statistical analysis (school-cluster bootstrap; weighted check); Sensitivity analysis; Discussion, Limitations |
| Study size | 10 | Explain how the study size was arrived at | Methods, Analytic samples (all eligible records in participating schools; no sample size calculation) |
| Quantitative variables | 11 | Explain how quantitative variables were handled in the analyses. If applicable, describe which groupings were chosen and why | Methods, Harmonization and operational definitions; Outcome (binary) |
| Statistical methods | 12 | (a) Describe all statistical methods, including those used to control for confounding | Methods, Statistical analysis (descriptive; no adjustment for confounding) |
| | | (b) Describe any methods used to examine subgroups and interactions | Methods, Statistical analysis (five identity groups and contrasts) |
| | | (c) Explain how missing data were addressed | Methods, Outcome; Analytic samples (records with a missing outcome excluded) |
| | | (d) If applicable, describe analytical methods taking account of sampling strategy | Methods, Statistical analysis (school-cluster bootstrap; sampling weights); Table S1 |
| | | (e) Describe any sensitivity analyses | Methods, Statistical analysis; Sensitivity analysis |

| Section and item | No. | Recommendation | Where reported |
| --- | --- | --- | --- |
| **Results** | | | |
| Participants | 13 | (a) Report numbers of individuals at each stage of study | Methods, Data source and design (flagged records); Analytic samples; Results, Sample; Table 1 |
| | | (b) Give reasons for non-participation at each stage | Methods, Data source and design (response validity flags; voluntary district participation; 2020–21 response rates) |
| | | (c) Consider use of a flow diagram | Not used; record counts by stage are in Methods, Analytic samples, and Table 1 |
| Descriptive data | 14 | (a) Give characteristics of study participants and information on exposures and potential confounders | Results, Sample (survey year, grade, schools); Table 2 (identity groups) |
| | | (b) Indicate number of participants with missing data for each variable of interest | Methods, Analytic samples (227,777 records, 206,482 with the outcome) |
| Outcome data | 15 | Report numbers of outcome events or summary measures | Results, Sample; Tables 1–3 |
| Main results | 16 | (a) Give unadjusted estimates and, if applicable, confounder-adjusted estimates and their precision | Results; Tables 1–3; Figures 1 and 2 (unadjusted estimates with 95% CIs) |
| | | (b) Report category boundaries when continuous variables were categorized | Not applicable |
| | | (c) If relevant, consider translating estimates of relative risk into absolute risk for a meaningful time period | Results, Exclusion under single-race eligibility (prevalence differences reported with ratios) |
| Other analyses | 17 | Report other analyses done—eg analyses of subgroups and interactions, and sensitivity analyses | Results, Identity groups; Sensitivity analyses; Table 3; Tables S1–S3 |
| **Discussion** | | | |
| Key results | 18 | Summarise key results with reference to study objectives | Discussion, paragraph 1 |
| Limitations | 19 | Discuss limitations of the study, taking into account sources of potential bias or imprecision | Discussion, Limitations |
| Interpretation | 20 | Give a cautious overall interpretation of results considering objectives, limitations, multiplicity of analyses, results from similar studies, and other relevant evidence | Discussion |
| Generalisability | 21 | Discuss the generalisability (external validity) of the study results | Discussion, Limitations |
| **Other information** | | | |
| Funding | 22 | Give the source of funding and the role of the funders for the present study and, if applicable, for the original study on which the present article is based | Financial Support |

*Note.* Checklist items reproduced from the STROBE Statement checklist for cross-sectional studies (version 4, https://www.strobe-statement.org). The original checklist asks that items 8, 13, 14 and 15 give information separately for exposed and unexposed groups; here they are reported separately for respondents retained and excluded under single-race eligibility.
